# The Association of Lipoprotein (a) with Peripheral Arterial Disease

**DOI:** 10.64898/2026.11.30.26367305

**Authors:** OA Sanchez, N Skeik, K Feldewerd, L Stanberry, G Benson, D. M Miedema

**Author notes:** Address for Correspondence: Otto A. Sánchez, M.D., Ph.D. Prevention and Population Health. Nolan Center for Cardiovascular Disease 920 East 28th Street, Suite 480 | Minneapolis, MN 55407-1139.

## Abstract

**Background:** Lipoprotein(a) [Lp(a)] is associated with peripheral artery disease (PAD), but the nature of this relationship—specifically whether it is linear and if an inflection point exists—remains poorly defined.

**Methods:** This retrospective study analyzed electronic health records from patients who underwent Lp(a) testing at a Midwestern healthcare system (2018–2022). Lp(a) values reported in mg/dL were converted to nmol/L using a validated regression equation. We used restricted cubic spline (RCS) analysis to assess the linearity of the association between log-transformed Lp(a) and the odds ratio (OR) of prevalent PAD.

**Results:** The cohort included 2,884 patients and was 54% male and 92% white, with a median (IQR) age of 62 (54, 69) years. Prevalent PAD was present in 8.6% of patients. Comorbidities included dyslipidemia (93%), hypertension (61%), diabetes (18%), and smoking (5.4%). After adjusting for age, sex, body mass index, diabetes, smoking, dyslipidemia, and statin use, the OR for prevalent PAD was 1.35 (95% CI: 1.20–1.52, p < 0.001) per 1 SD increase in Lp(a) (nmol/L). RCS analysis revealed a significant non-linear association, with a distinct inflection point identified at an Lp(a) plasma value of 95.5 nmol/L.

**Conclusion:** Lp(a) levels are positively and non-linearly associated with the OR of prevalent PAD. The risk of PAD increases substantially once plasma Lp(a) exceeds 95.5 nmol/L, suggesting a potential threshold for clinical risk stratification.

## Introduction

Lipoprotein (a) [Lp(a)] is known to cause inflammation-mediated endothelial dysfunction, promoting atherogenesis and thrombosis^1–3^ and is positively associated with incident atherosclerotic cardiovascular disease (ASCVD) and all-cause mortality.^4–6^ The positive association between incident ASCVD and plasma Lp(a) levels is independent of low-density lipoprotein cholesterol (LDL-C),^7^ and the risk is similar in whites and African American populations.^8^

Prevalent and incident peripheral artery disease (PAD) is among the ASCVD conditions positively associated with Lp(a).^9^ However, studies evaluating the association between Lp(a) and PAD to determine the type of association (linear or non-linear) and whether a cutoff value exists above which the risk of prevalent or incident PAD increases significantly have shown mixed results (2, 10-13). The inconsistency in the results and the lack of clarity regarding an inflection point prevent choosing a clinical target to lower Lp(a) when Lp(a) treatment becomes available.

Therefore, this analysis aims to determine whether Lp(a) is associated with PAD prevalence and whether this relationship is linear or nonlinear. Additionally, if the relationship is nonlinear, identify a cutoff value above which PAD prevalence significantly increases.

## Methods

This retrospective observational study (n = 2,884) used clinical data extracted from electronic health records (EHRs) of patients who were tested for Lp(a) and attended at least two occasions at an ambulatory primary care (family practice, internal medicine, OB/GYN) or cardiology at a large Midwestern healthcare system across Minnesota and Wisconsin between January 1, 2018, and December 31, 2022. However, because Lp(a) is recommended to be measured at least once in a lifetime, we obtained Lp(a) values for some patients dating back to 2004. We excluded patients who did not consent to the use of their records for research. We extracted information on diagnoses, laboratory tests, and medications using the International Classification of Diseases (ICD)-10 and CPT codes. This study was approved by the Allina Health Institutional Review Board as IRB-exempt (reference number 2074749-1).

This study included adults aged 40 to 79 who had at least two ambulatory clinic visits within the study period (January 1, 2018, and December 31, 2022). Data extracted included demographics, anthropometric measures, and social and behavioral factors such as smoking habits. We also recorded the use of statins, proprotein convertase subtilisin/kexin type 9 inhibitors (PCSK9i), or ezetimibe, as well as blood pressure-lowering medications by mechanism of action, from medication records collected at the most recent clinic visit during the study period. Medication data reflect prescriptions, not confirmed active use. We excluded one patient with an Lp(a) value of 2,473.5 nmol/L because this value may have been a lab error, as Lp(a) values >530 nmol/L are considered above the 99^th^ percentile.^10^

The diagnosis of peripheral artery disease included individuals who were diagnosed with PAD between January 1, 2018, and December 31, 2022, identified by ICD codes for any of the following: atherosclerosis of native arteries of the extremities (ICD, I70.2/I73.9), PAD stenting (ICD, 173.9), presence of a peripheral vascular angioplasty implant, graft restenosis within a stent (ICD, Z95.820 and Z95.5), restenosis within the stent (ICD, T82.856), and acquired limb absence (ICD, Z89) accompanied or caused by I70.2/I73.9. Additionally, comorbid conditions included myocardial infarction, ischemic stroke, percutaneous coronary intervention, coronary artery bypass surgery, diabetes, hypertension, and dyslipidemia, which were extracted from the patient’s list of active medical problems up to December 31, 2022. Dyslipidemia was defined as hypercholesterolemia, hyperlipidemia, or hyperlipoproteinemia.

After 5/4/2016, Lp(a) mass concentration (mg/dL) assessment involved switching from Beckman Immage rate nephelometry assays to Siemens BNII immunoturbidimetric assays, which continued until 3/16/2021. After this date, Lp(a) levels were measured in particle number (nmol/L) using LabCorp immunoturbidimetric assays (LabCorp Burlington - Center for Esoteric Testing, Burlington, NC). Our cohort consisted of 1,433 patients who had Lp(a) measured in mg/dL and 1,451 measured in nmol/L. Lp(a) was converted from mg/dL to nmol/L using the regression equation from the Copenhagen Population Study in 13,930 individuals.^4^

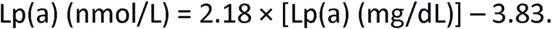

In our dataset, n = 179 patients had Lp(a) values measured in both mg/dL and nmol/L at different time points. The correlation between the observed and converted (estimated) values, determined using the Copenhagen Population Study equation, was R^2^ = 0.76 (p < 0.001), Figure 1A. At Lp(a) plasma values greater than 200 nmol/L, the correlation between original and converted values loses strength, Figure 1B. To further assess the accuracy of the conversion method, we calculated the mean absolute percent error (MAPE) using the formula described by Myttenaere et al.^11^

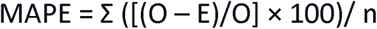

**Figure 1.**
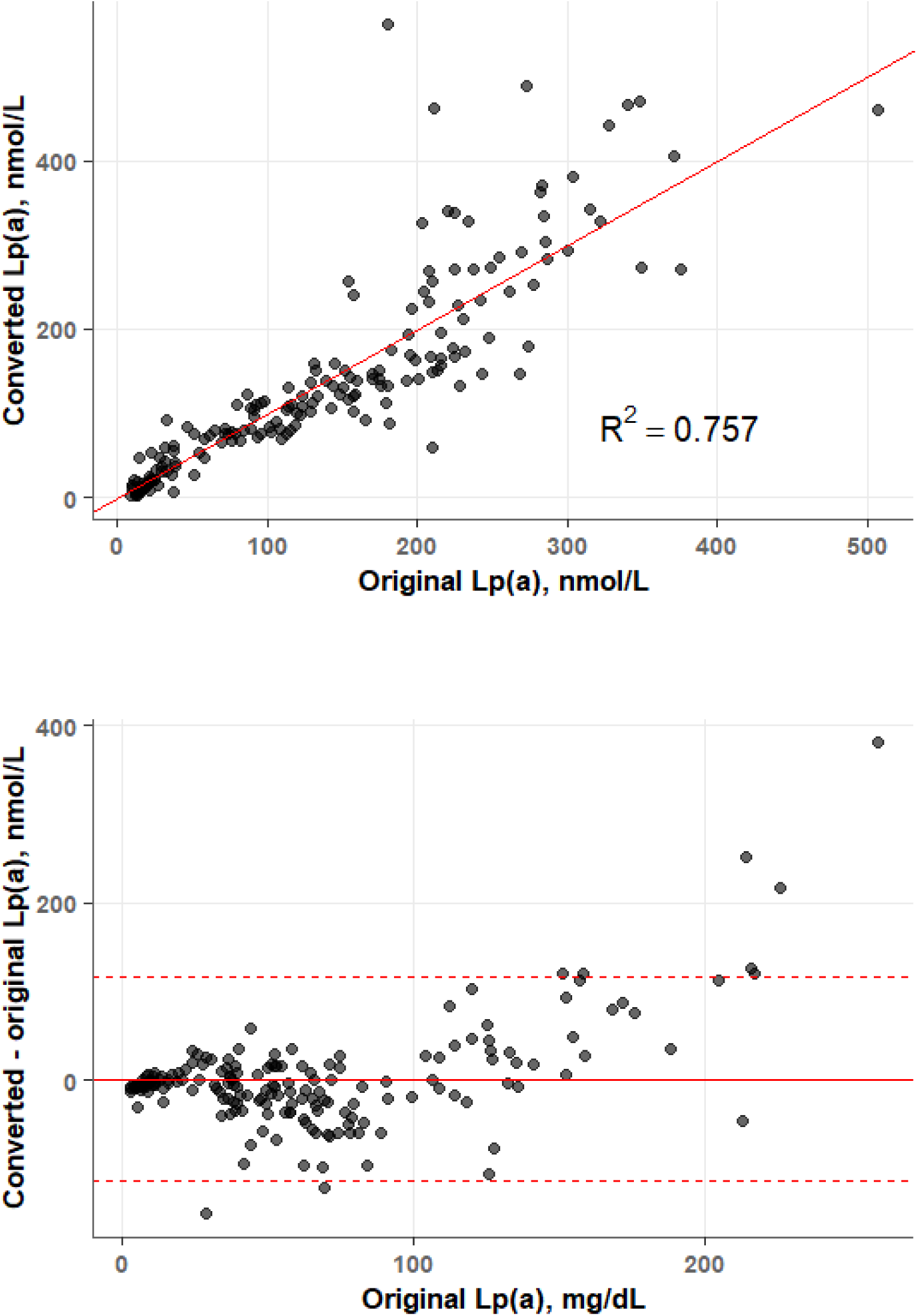
Correlation between Lp(a) in nmol/L original value and their estimated Lp(a) following conversion from Lp(a) in mg/dL in those patients who had Lp(a) measured in both units (n = 179) (A) and the relationship between the original value of Lp(a) and the difference between the original and the converted (B).

Where O = observed value, E = estimated value, and n = number of patients. For these 179 patients, the MAPE was 1.38%.

### Statistical analysis

We expressed continuous and categorical variables as median (IQR) and counts and percentages, respectively. Skewed data were log-transformed. We used the Wilcoxon rank-sum test for continuous measures and Pearson’s Chi-squared test for categorical measures to compare demographic, clinical, and outcome variables between groups. For patients with repeated Lp(a) measurements, the mean of all values was used in the statistical analysis. We used logistic regression to estimate the odds ratio for PAD as a function of log-transformed Lp(a) (nmol/L). Models were adjusted for the following confounders: Model 1: age and sex. Model 2 = model 1 + current or former smoker, body mass index (BMI), diabetes, hypercholesterolemia, and statin treatment. We used restricted cubic spline analysis (RCS) to test for non-linearity, with five knots at the 5th, 27.5th, 50th, 72.5^th^, and 95^th^ percentiles. The fitted curve was used to determine the presence of a cutoff value of Lp(a) at which the odds ratio of PAD substantially increases. All analyses were performed using R version 4.3.0 (R Core Development) in the RStudio 2023 (Posit Software, PBC) environment.

## Results

Overall, the sample of 2,884 patients consisted of slightly over half males (54%), a median (IQR) age of 62 (54, 69), and mostly whites (92%). Most patients were never smokers (60%), and only 5.4% were current smokers. Risk factors for ASCVD are prevalent, as 93% of patients are diagnosed with dyslipidemia, 61% are hypertensive (HTN), and 18% are known diabetics. Comorbidities in this group include CVD (17%), previous myocardial infarction [MI (14%)], congestive heart failure [CHF (13%)], chronic kidney disease [CKD (10%)], and chronic obstructive pulmonary disease [COPD (7.6%)]. PAD was diagnosed in 248 (8.6%) of the cohort.

When categorizing the cohort by plasma levels of Lp(a) in nmol/L, it is shown that the distribution is skewed to the right, with more than half (56%) of the sample with values <30 nmol/L, and 24.8% of the patients having Lp(a) plasma values > 125 nmol/L, Figure 2. The median (IQR) Lp(a) plasma level for the whole cohort was 42.0 (16.4, 124.1) nmol/L. However, those with PAD had higher Lp(a) plasma values than those without PAD, with a median (IQR) of 71.4 (24.2, 177.7) nmol/L vs 40.2 (16.0, 119.6) nmol/L, p < 0.001, Table 2. There was a greater proportion of patients with dyslipidemia among those with Lp(a) >125 nmol/L than those with Lp(a) <30 nmol/L (97% vs 90%). Similarly, there is a greater proportion of patients with hypertension (62% vs 58%), MI (17% vs 13%), CVD (21% vs 15%), and PAD (12% vs 6.2%) among those with Lp(a) >125 nmol/L than in those with Lp(a) <30 nmol/L, Table 1.

**Figure 2.**
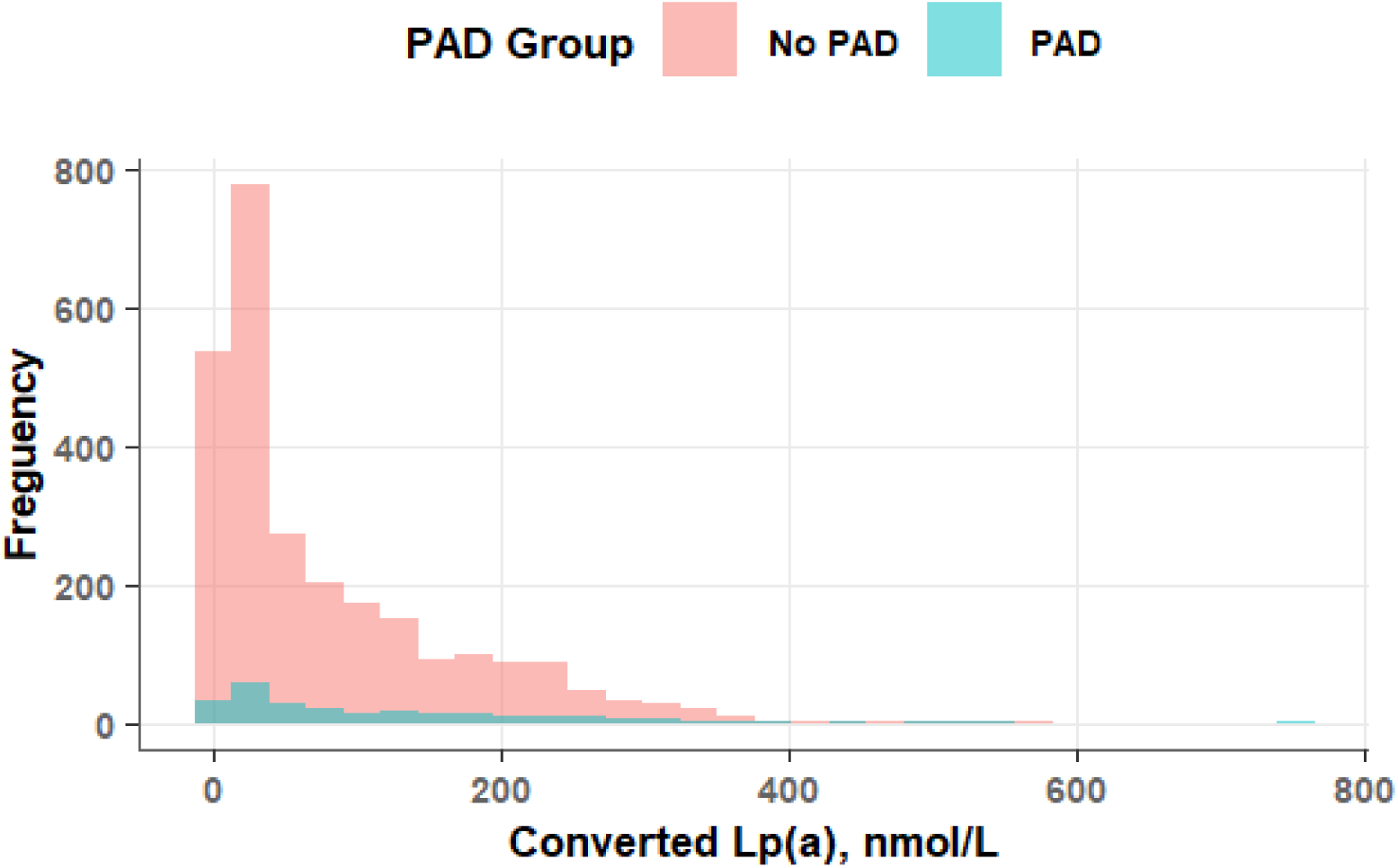
Histogram of Lp(a) in those with and without peripheral artery disease. PAD = peripheral artery disease.

**Table 1.** Demographics, social behavior, anthropometric, cardiovascular, and metabolic characteristics, and comorbidity prevalence.

| **Characteristic** | **Overall**<br>N = 2,884 | **< 30**<br>N = 1,209 | **(30,74]**<br>N = 580 | **(75,99]**<br>N = 205 | **(100,125]**<br>N = 175 | **> 125**<br>N = 715 | **p-value** |
|---|---|---|---|---|---|---|---|
| Male, n (%) | 1,570 (54%) | 683 (56%) | 314 (54%) | 104 (51%) | 101 (58%) | 368 (51%) | 0.2 |
| Age | 62 (54, 69) | 62 (54, 69) | 62 (53, 70) | 63 (53, 69) | 62 (54, 70) | 62 (54, 69) | >0.9 |
| Smoking Status, n (%) |  |  |  |  |  |  | 0.8 |
| Never | 1,723 (60%) | 724 (60%) | 344 (59%) | 128 (62%) | 101 (58%) | 426 (60%) |  |
| Former | 1,003 (35%) | 411 (34%) | 201 (35%) | 69 (34%) | 65 (37%) | 257 (36%) |  |
| Current | 157 (5.4%) | 74 (6.1%) | 34 (5.9%) | 8 (3.9%) | 9 (5.1%) | 32 (4.5%) |  |
| Race, n (%) |  |  |  |  |  |  | <0.001 |
| White | 2,666 (92%) | 1,139 (94%) | 519 (89%) | 189 (92%) | 162 (93%) | 657 (92%) |  |
| Black or African American | 63 (2.2%) | 5 (0.4%) | 20 (3.4%) | 7 (3.4%) | 3 (1.7%) | 28 (3.9%) |  |
| Asian | 80 (2.8%) | 41 (3.4%) | 18 (3.1%) | 4 (2.0%) | 4 (2.3%) | 13 (1.8%) |  |
| Other | 17 (0.6%) | 5 (0.4%) | 3 (0.5%) | 0 (0%) | 2 (1.1%) | 7 (1.0%) |  |
| Unknown | 58 (2.0%) | 19 (1.6%) | 20 (3.4%) | 5 (2.4%) | 4 (2.3%) | 10 (1.4%) |  |
| BMI, Kg/m<sup>2</sup> | 28.3 (24.9, 32.5) | 28.3 (24.9, 32.7) | 28.3 (25.1, 33.1) | 27.9 (24.6, 31.7) | 28.4 (25.6, 31.5) | 28.1 (24.7, 32.4) | 0.4 |
| SBP, mmHg | 124 (114, 132) | 124 (114, 132) | 122 (114, 132) | 124 (115, 133) | 125 (116, 132) | 122 (114, 132) | 0.4 |
| Diabetes, n (%) | 527 (18%) | 219 (18%) | 108 (19%) | 31 (15%) | 28 (16%) | 141 (20%) | 0.6 |
| Dyslipidemia, n (%) | 2,672 (93%) | 1,083 (90%) | 532 (92%) | 199 (97%) | 164 (94%) | 694 (97%) | <0.001 |
| HTN, n (%) | 1,751 (61%) | 703 (58%) | 368 (63%) | 117 (57%) | 117 (67%) | 446 (62%) | 0.042 |
| HDL, mg/dL | 51 (41, 62) | 50 (41, 62) | 51 (40, 62) | 51 (42, 64) | 49 (41, 61) | 51 (42, 63) | 0.2 |
| LDL, mg/dL | 93 (67, 132) | 94 (65, 132) | 91 (65, 137) | 99 (75, 133) | 97 (74, 137) | 88 (66, 123) | 0.077 |
| Total Chol, mg/dL | 171 (138, 212) | 174 (138, 214) | 169 (138, 219) | 176 (145, 212) | 177 (139, 213) | 165 (135, 205) | 0.12 |
| MI, n (%) | 412 (14%) | 161 (13%) | 92 (16%) | 19 (9.3%) | 18 (10%) | 122 (17%) | 0.011 |
| COPD, n (%) | 220 (7.6%) | 80 (6.6%) | 57 (9.8%) | 14 (6.8%) | 12 (6.9%) | 57 (8.0%) | 0.2 |
| CHF, n (%) | 362 (13%) | 138 (11%) | 80 (14%) | 21 (10%) | 18 (10%) | 105 (15%) | 0.13 |
| CKD, n (%) | 294 (10%) | 126 (10%) | 63 (11%) | 19 (9.3%) | 13 (7.4%) | 73 (10%) | 0.7 |
| CVD, n (%) | 478 (17%) | 181 (15%) | 91 (16%) | 32 (16%) | 26 (15%) | 148 (21%) | 0.018 |
| PAD, n (%) | 248 (8.6%) | 75 (6.2%) | 52 (9.0%) | 17 (8.3%) | 18 (10%) | 86 (12%) | <0.001 |

Values are expressed as median interquartile range (Q1, Q3). BMI = body mass index. SBP = systolic blood pressure. HTN = hypertension. HDL = high-density lipoprotein. LDL = low-density lipoprotein. Chol = cholesterol. MI = myocardial infarction. COPD = chronic obstructive pulmonary disease. CHF = congestive heart failure. CKD = chronic kidney disease. CVD = cardiovascular disease. PAD = peripheral artery disease.

**Table 2.** Median (IQR) between patients with and without PAD and distribution of PAD by categories of Lp(a) in nmol/L.

| **Characteristic** | **Overall**<br>N = 2,884 | **No PAD**<br>N = 2636 | **PAD**<br>N = 248 | **p-value** |
|---|---|---|---|---|
| Lp(a), nmol/L | 42.0 (16.40, 124.1) | 40.2 (16.0, 119.6) | 71.4 (24.2, 177.7) | <0.001 |
| Lp(a) nmol/L Group |  |  |  | <0.001 |
| < 30, n (%) | 1,209 (42%) | 1,134 (43%) | 75 (30%) |  |
| (30 - 74), n (%) | 580 (20%) | 528 (20%) | 52 (21%) |  |
| (75 -99), n (%) | 205 (7.1%) | 188 (7.1%) | 17 (6.9%) |  |
| (100 – 125), n (%) | 175 (6.1%) | 157 (6.0%) | 18 (7.3%) |  |
| > 125, n (%) | 715 (25%) | 629 (24%) | 86 (35%) |  |

Values are expressed as median (IQR).

Unadjusted logistic regression analysis showed that the odds ratio for prevalent PAD rose with each increase in standardized Lp(a) level, with an OR (95% CI) of 1.29 (1.16, 1.44), p < 0.001. After adjusting for age and sex, the OR for prevalent PAD (95% CI) was 1.30 (1.17, 1.45), p <0.001, data not shown. After further adjustment for risk factors associated with PAD (age, sex, BMI, diabetes, statin prescription, smoking, and dyslipidemia), the OR for prevalent PAD (95% CI) further increased to 1.35 (1.20, 1.52), p < 0.001, Table 3. In addition, age, being male, being diabetic, and being a current or former smoker were associated with an increased OR for prevalent PAD, Table 3. Whereas BMI, being on statins, or being diagnosed with dyslipidemia were not associated with an increased OR for prevalent PAD Table 3.

**Table 3.** Odds ratio for peripheral artery disease adjusted for variables of interest.

| **Variables** | **OR** | **95% CI** | **p-value** |
|---|---|---|---|
| Standardized Lp(a) unit nmol/L | 1.35 | 1.20, 1.52 | <0.001 |
| Age | 1.06 | 1.04, 1.08 | <0.001 |
| Male | 1.42 | 1.07, 1.90 | 0.017 |
| BMI | 1.01 | 0.98, 1.03 | 0.6 |
| Diabetes | 2.91 | 2.16, 3.92 | <0.001 |
| Statin | 1.28 | 0.94, 1.77 | 0.13 |
| Smoking Status |  |  |  |
| Never | — | — |  |
| Former | 2.60 | 1.93, 3.53 | <0.001 |
| Current | 5.80 | 3.55, 9.32 | <0.001 |
| Dyslipidemia | 0.94 | 0.45, 2.29 | 0.9 |

BMI = body mass index. Mean (SD) for Lp(a) = 83 (91) nmol/L.

The adjusted OR for prevalent PAD by categories of plasma levels of Lp(a) showed that the OR for prevalent PAD were 58% (p = 0.02), 68% (p = 0.08), 86% (p = 0.03) and 2.23-fold (p < 0.001), greater in those with Lp(a) plasma values of 30-74, 75-99, 100-125, and >125 nmol/L, respectively, than in those with Lp(a) plasma values <30 nmol/L, Table 4. The restricted cubic spline analysis revealed a non-linear association (p < 0.001) between continuous plasma levels of Lp(a) and the odds ratio for prevalent PAD. In addition, an inflection point was identified at an Lp(a) plasma level of 95.5 nmol/L (Figure 3).

**Figure 3.**
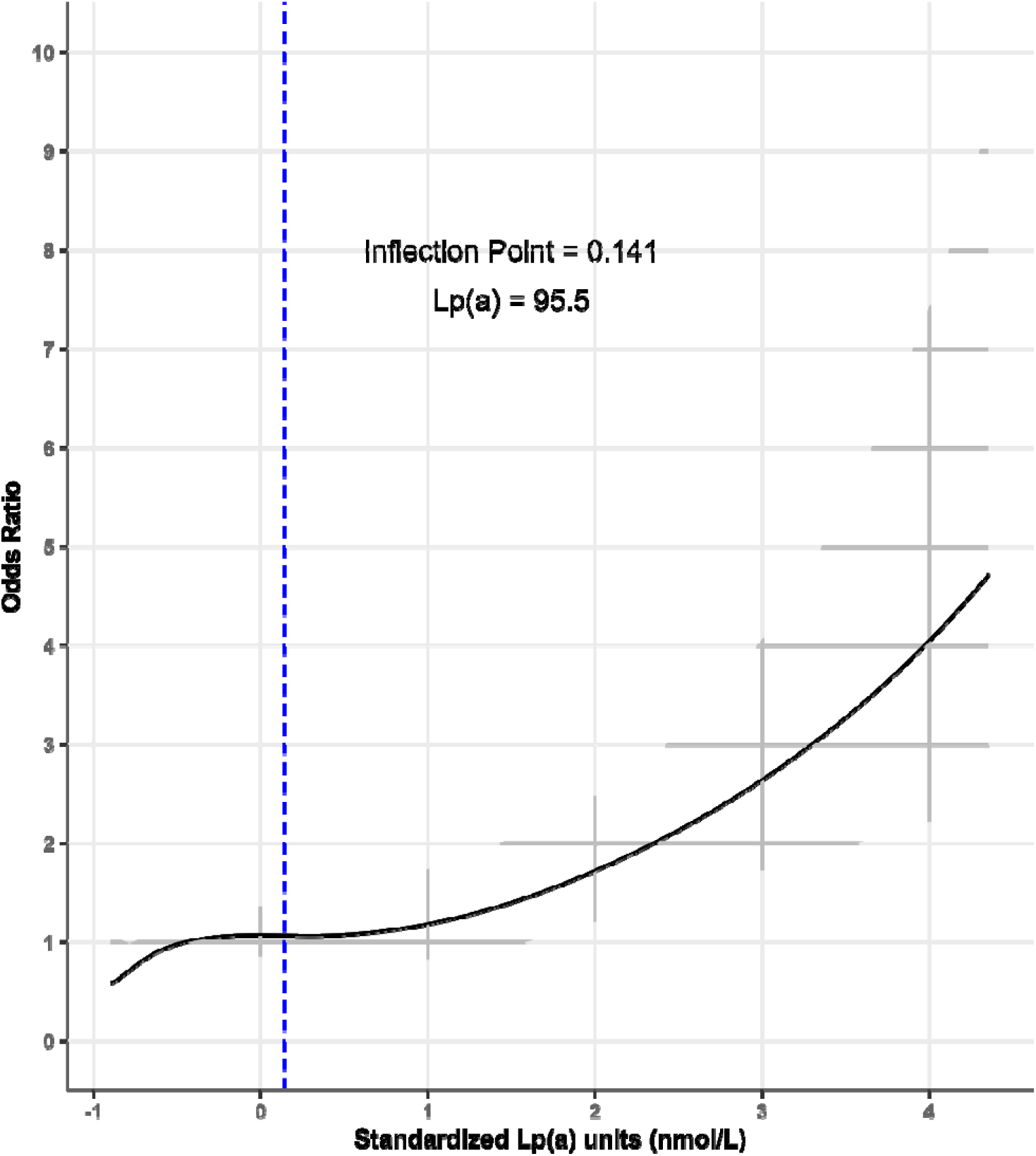
Restricted cubic spline analysis modeling the association between continuous plasma values of Lp(a) and the unadjusted odds ratio of peripheral artery disease.

**Table 4.**
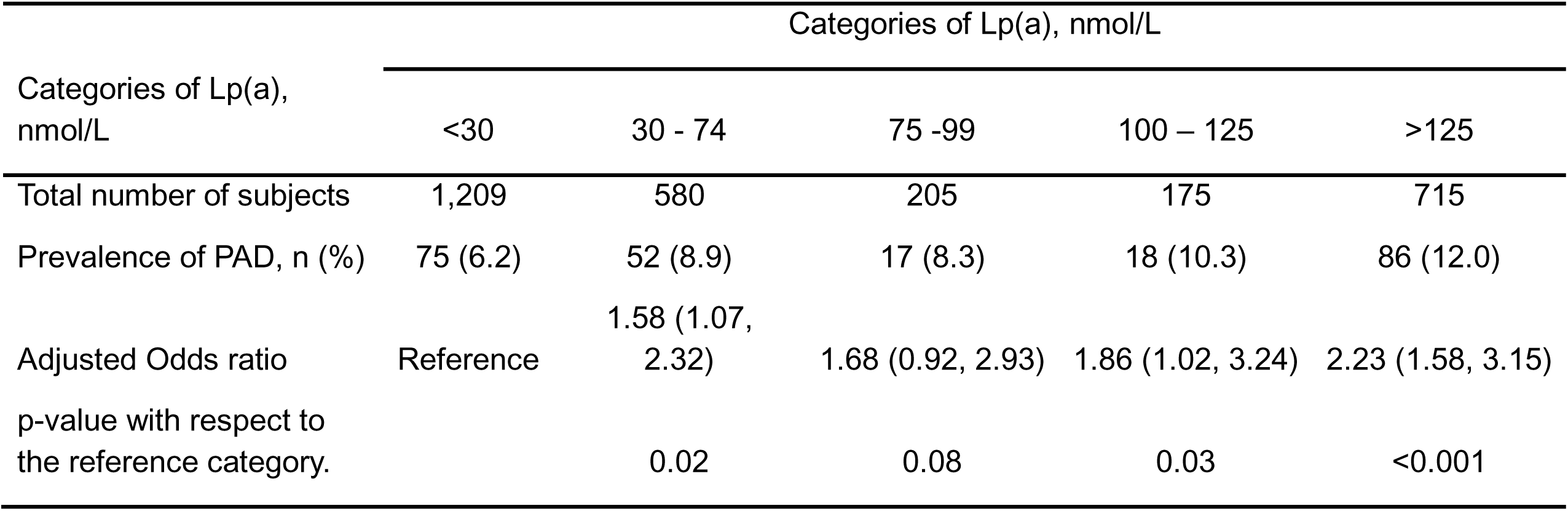
The adjusted odds ratio for PAD by category of Lp(a).

|  | Categories of Lp(a), nmol/L |  |  |  |  |
| Categories of Lp(a), nmol/L | <30 | 30 - 74 | 75 -99 | 100 – 125 | >125 |
|---|---|---|---|---|---|
| Total number of subjects | 1,209 | 580 | 205 | 175 | 715 |
| Prevalence of PAD, n (%) | 75 (6.2) | 52 (8.9) | 17 (8.3) | 18 (10.3) | 86 (12.0) |
| Adjusted Odds ratio | Reference | 1.58 (1.07, 2.32) | 1.68 (0.92, 2.93) | 1.86 (1.02, 3.24) | 2.23 (1.58, 3.15) |
| p-value with respect to the reference category. |  | 0.02 | 0.08 | 0.03 | <0.001 |

## Discussion

This retrospective observational study demonstrated a positive association between plasma Lp(a) levels and the OR for prevalent PAD in a cohort of patients at a large Midwestern health system. The association strengthened after adjusting for known PAD risk factors. The association between plasma Lp(a) levels and the OR for prevalent PAD was non-linear, with a significant rise in the OR for prevalent PAD at plasma Lp(a) levels of 95.5 nmol/L. This finding could have clinical implications regarding treatment goals for lowering Lp(a) to reduce PAD risk.

The presence of an inflection point above which the OR for prevalent PAD substantially increases adds to the previously confirmed report of a positive association between plasma Lp(a) levels and both prevalent and incident PAD.^5, 12–15^ Results by Chen et al.^16^ report a linear association between Lp(a) and the odds ratio (OR) for prevalent PAD. In this study, it was reported that for each standard deviation (SD) increase in Lp(a) or each unit increase in the normalized Lp(a) (Log10Lp(a)), the OR of prevalent PAD increased by 25.7% and 80.3%, respectively.^16^ However, tests for non-linearity were non-significant. Data from the Multi-Ethnic Study on Atherosclerosis (MESA) study showed a positive association between Lp(a) and risk of PAD, but only in Hispanic men and women; unfortunately, non-linear associations were not tested.^13^ A study by Thomas et al.^12^ found a non-linear association between Lp(a) and the risk of incident PAD using restricted cubic spline analysis, but no cutoff value was reported. Similarly, Gurdasani et al.^5^ found a non-linear association between Lp(a) and PAD-related hospitalization and mortality, but did not report a cutoff value. Interestingly, although the InCHIANTI Study^14^ did not test for non-linear associations between Lp(a) and the OR of prevalent PAD, the adjusted OR for prevalent PAD defined as an ankle-brachial index (ABI) < 0.90 only increased when Lp(a) was greater than 32.8 mg/dL (67.7 nmol/L). Furthermore, when a Dx criterion for PAD was defined by an ABI of < 0.70, Lp(a) was positively associated with an increased OR of prevalent PAD when Lp(a) was greater than 12.4 mg/dL (23.2 nmol/L). The inconsistency in the results and the lack of clarity regarding an inflection point prevent choosing a clinical target to lower Lp(a) when Lp(a) treatment becomes available.

We showed that the inflection point where the OR of prevalent PAD substantially increases occurred at a plasma value above that observed by Thomas et al. but below the levels currently considered high/very high risk (>125 nmol/L), indicating that the potential target for preventing PAD or its complications may lie below the currently recommended guidelines.^17^ However, the study by Madsen et al.^18^ showed that to decrease the risk for secondary major advanced cardiovascular events (MACE), plasma Lp(a) should be lowered by 50 mg/dL or 105 nmol/L. Our RCS analysis model also showed that the ORs for prevalent PAD progressively decrease, but at levels below 95.5 nmol/L, they plateau with no further decreases. Therefore, there may be no further benefit in continuing to lower Lp(a) below a yet-to-be-determined plasma Lp(a) level.

Plasma Lp(a) has also been used to predict clinical outcomes related to PAD.^19–21^ For example, in the EPIC-Norfolk prospective, population-based study with 212,981 person-years of follow-up, each 2.7-fold increase in plasma Lp(a) levels was associated with a 37% increase in the risk of PAD-related hospitalizations and death, independent of LDL-C levels.^5^ In addition, they also found that there was a two-fold increased risk of PAD-related hospitalizations and death between the first and fourth quartiles of plasma Lp(a).^5^ Furthermore, plasma Lp(a) is a promising residual risk factor for long-term clinical prognosis in PAD, showing that following a median follow-up of 5.7 years, the incidence of leg events (amputation, progression of a new stenosis or restenosis, and falling in the ankle/brachial index), cardiovascular-related deaths, and all-cause death was greater at plasma Lp(a) levels ≥21.1 mg/dl when compared to Lp(a) levels <21.1 mg/dl.^22^ However, a propensity-matched analysis performed on two balanced cohorts of 3,397 patients did not find an association between 1-year rates of myocardial infarction, stroke, major adverse cardiovascular events (MACE), or all-cause mortality and major adverse limb events (MALE) and plasma levels of Lp(a) in patients with PAD.^23^ This last analysis may indicate that Lp(a) is a more useful predictor for long-term than short-term events.

The results from this study suggest a target for lowering plasma Lp(a) and potentially reducing the risk of prevalent and incident PAD or PAD events (critical limb ischemia, limb revascularization, or amputation) in those already with PAD. The beneficial effects of lowering plasma Lp(a) have been demonstrated in the ODYSSEY OUTCOMES Randomized Clinical Trial, in which a marked reduction in PAD-related clinical events, independent of LDL-C, occurred when plasma Lp(a) was lowered by 70.6% with the use of a PCSK9 inhibitor.^24^ Lowering plasma Lp(a) could also be used to improve mobility, as shown in patients with PAD undergoing weekly lipoprotein apheresis who lowered plasma Lp(a) by 56% and increased walking distance from a mean (SD) of 87 (60) m to 402 (119) m and raised transcutaneous partial oxygen pressure from a mean (SD) of 42.9 (2.3) mmHg to 61 (4.6) mmHg in 24 months.^25^ These beneficial effects of lowering plasma Lp(a) for PAD outcomes could be assessed with RNA-targeted agents, including antisense oligonucleotides (ASOs) and small interfering RNAs that can lower Lp(a) by over 80%.^26^

### Limitations and strengths

The retrospective study design partially limits the validity of the results because of selection bias and the difficulty of establishing the temporal relationship between Lp(a) and PAD prevalence. In this cohort, most patients tested for Lp(a) had known ASCVD, introducing significant selection bias.^27^ However, after adjusting for ASCVD risk factors, the association between Lp(a) and PAD strengthened. The lack of diversity in our cohort is another potential factor that can limit the accuracy of our findings, as the cohort consisted mostly of Whites individuals. However, it has been shown that the association between Lp(a) and incident ASCVD does not vary by sex or among race or ethnic groups.^28^ Plasma levels of Lp(a) are genetically determined and do not vary over time.^29, 30^ Therefore, unlike other retrospective studies, temporality is less of a concern when assessing the association between Lp(a) and PAD. Another limitation was the need to convert Lp(a) plasma values from mg/dL to nmol/L. However, using a validated equation with a large sample size and a small mean absolute percentage measurement error allowed us to be confident that our results are accurate.

## Conclusion

This study showed a non-linear positive association between Lp(a) and prevalent PAD. Furthermore, we found that at an Lp(a) of 95.5 nmol/L, the OR for prevalent PAD substantially increases, indicating a potential target below which to lower Lp(a). Further large-scale multicenter clinical trials are needed to assess the impact of isolated Lp(a) lowering on important PAD outcomes.

## Data Availability

All data produced in the present study are available upon reasonable request to the authors.

## Acknowledgements

The authors are grateful for the generous support from the Stuart Nolan Family in establishing the Nolan Family Center for Cardiovascular Health.

## Disclosures

None

## Notes

### Competing Interest Statement

The authors have declared no competing interest.

### Author Declarations

This study was approved by the Allina Health Institutional Review Board as IRB-exempt (reference number 2074749-1).

## References

1. Brosolo G, Da Porto A, Marcante S, Picci A, Capilupi F, Capilupi P, Bulfone L, Vacca A, Bertin N, Vivarelli C, Comand J, Catena C and Sechi LA. Lipoprotein(a): Just an Innocent Bystander in Arterial Hypertension? Int J Mol Sci. 2023;24.

2. Volgman AS, Koschinsky ML, Mehta A and Rosenson RS. Genetics and Pathophysiological Mechanisms of Lipoprotein(a)-Associated Cardiovascular Risk. J Am Heart Assoc. 2024;13:e033654.

3. Pirro M, Bianconi V, Paciullo F, Mannarino MR, Bagaglia F and Sahebkar A. Lipoprotein(a) and inflammation: A dangerous duet leading to endothelial loss of integrity. Pharmacol Res. 2017;119:178–187.

4. Langsted A, Kamstrup PR and Nordestgaard BG. High lipoprotein(a) and high risk of mortality. Eur Heart J. 2019;40:2760–2770.

5. Gurdasani D, Sjouke B, Tsimikas S, Hovingh GK, Luben RN, Wainwright NW, Pomilla C, Wareham NJ, Khaw KT, Boekholdt SM and Sandhu MS. Lipoprotein(a) and risk of coronary, cerebrovascular, and peripheral artery disease: the EPIC-Norfolk prospective population study. Arterioscler Thromb Vasc Biol. 2012;32:3058–65.

6. Patel AP, Wang M, Pirruccello JP, Ellinor PT, Ng K, Kathiresan S and Khera AV. Lp(a) (Lipoprotein[a]) Concentrations and Incident Atherosclerotic Cardiovascular Disease: New Insights From a Large National Biobank. Arterioscler Thromb Vasc Biol. 2021;41:465–474.

7. Rikhi R, Hammoud A, Ashburn N, Snavely AC, Michos ED, Chevli P, Tsai MY, Herrington D and Shapiro MD. Relationship of low-density lipoprotein-cholesterol and lipoprotein(a) to cardiovascular risk: The Multi-Ethnic Study of Atherosclerosis (MESA). Atherosclerosis. 2022;363:102–108.

8. Virani SS, Brautbar A, Davis BC, Nambi V, Hoogeveen RC, Sharrett AR, Coresh J, Mosley TH, Morrisett JD, Catellier DJ, Folsom AR, Boerwinkle E and Ballantyne CM. Associations between lipoprotein(a) levels and cardiovascular outcomes in black and white subjects: the Atherosclerosis Risk in Communities (ARIC) Study. Circulation. 2012;125:241–9.

9. Bhatia HS, Dalal S and Ross E. Peripheral arterial disease associated with elevated lipoprotein(a): a review of the evidence and treatment approaches. Curr Opin Lipidol. 2025;36:238–250.

10. Varvel S, McConnell JP and Tsimikas S. Prevalence of Elevated Lp(a) Mass Levels and Patient Thresholds in 532,359 Patients in the United States. Arterioscler Thromb Vasc Biol. 2016;36:2239–2245.

11. Arnaud de Myttenaere BG, Bénédicte Le Grand, Fabrice Rossi. Mean Absolute Percentage Error for regression models. Neurocomputing. 2016;192:38–48.

12. Thomas PE, Vedel-Krogh S, Nielsen SF, Nordestgaard BG and Kamstrup PR. Lipoprotein(a) and Risks of Peripheral Artery Disease, Abdominal Aortic Aneurysm, and Major Adverse Limb Events. J Am Coll Cardiol. 2023;82:2265–2276.

13. Forbang NI, Criqui MH, Allison MA, Ix JH, Steffen BT, Cushman M and Tsai MY. Sex and ethnic differences in the associations between lipoprotein(a) and peripheral arterial disease in the Multi-Ethnic Study of Atherosclerosis. J Vasc Surg. 2016;63:453–8.

14. Volpato S, Vigna GB, McDermott MM, Cavalieri M, Maraldi C, Lauretani F, Bandinelli S, Zuliani G, Guralnik JM, Fellin R and Ferrucci L. Lipoprotein(a), inflammation, and peripheral arterial disease in a community-based sample of older men and women (the InCHIANTI study). Am J Cardiol. 2010;105:1825–30.

15. Tunstall-Pedoe H, Peters SAE, Woodward M, Struthers AD and Belch JJF. Twenty-Year Predictors of Peripheral Arterial Disease Compared With Coronary Heart Disease in the Scottish Heart Health Extended Cohort (SHHEC). J Am Heart Assoc. 2017;6.

16. Chen C and Lv F. A Significant Correlation Between Lipoprotein(a) Levels and Peripheral Arterial Disease in Patients With Type 2 Diabetes Mellitus: A Retrospective Study. Br J Hosp Med (Lond). 2026;87:50381.

17. Arnett DK, Blumenthal RS, Albert MA, Buroker AB, Goldberger ZD, Hahn EJ, Himmelfarb CD, Khera A, Lloyd-Jones D, McEvoy JW, Michos ED, Miedema MD, Munoz D, Smith SC, Jr., Virani SS, Williams KA, Sr., Yeboah J and Ziaeian B. 2019 ACC/AHA Guideline on the Primary Prevention of Cardiovascular Disease: A Report of the American College of Cardiology/American Heart Association Task Force on Clinical Practice Guidelines. Circulation. 2019;140:e596–e646.

18. Madsen CM, Kamstrup PR, Langsted A, Varbo A and Nordestgaard BG. Lipoprotein(a)-Lowering by 50 mg/dL (105 nmol/L) May Be Needed to Reduce Cardiovascular Disease 20% in Secondary Prevention: A Population-Based Study. Arterioscler Thromb Vasc Biol. 2020;40:255–266.

19. Golledge J, Rowbotham S, Velu R, Quigley F, Jenkins J, Bourke M, Bourke B, Thanigaimani S, Chan DC and Watts GF. Association of Serum Lipoprotein (a) With the Requirement for a Peripheral Artery Operation and the Incidence of Major Adverse Cardiovascular Events in People With Peripheral Artery Disease. J Am Heart Assoc. 2020;9:e015355.

20. Sanchez Munoz-Torrero JF, Rico-Martin S, Alvarez LR, Aguilar E, Alcala JN, Monreal M and Investigators F. Lipoprotein (a) levels and outcomes in stable outpatients with symptomatic artery disease. Atherosclerosis. 2018;276:10–14.

21. Hishikari K, Hikita H, Nakamura S, Nakagama S, Mizusawa M, Yamamoto T, Doi J, Utsugi Y, Sudo Y, Kimura S, Ashikaga T, Takahashi A and Isobe M. Usefulness of Lipoprotein(a) for Predicting Clinical Outcomes After Endovascular Therapy for Aortoiliac Atherosclerotic Lesions. J Endovasc Ther. 2017;24:793–799.

22. Sakata K, Kumakura H, Funada R, Matsuo Y, Nakashima K, Iwasaki T and Ichikawa S. Lipoprotein(a) is a Promising Residual Risk Factor for Long-Term Clinical Prognosis in Peripheral Arterial Disease. Ann Vasc Dis. 2022;15:186–192.

23. Yousafzai O, Kanwal K, Annie F and Rinehart S. One-Year Outcomes in PAD Patients With Elevated Lipoprotein(a): A Propensity-Matched Analysis. Am J Cardiol. 2026;258:24–26.

24. Schwartz GG, Steg PG, Szarek M, Bittner VA, Diaz R, Goodman SG, Kim YU, Jukema JW, Pordy R, Roe MT, White HD, Bhatt DL, Committees OO and Investigators*. Peripheral Artery Disease and Venous Thromboembolic Events After Acute Coronary Syndrome: Role of Lipoprotein(a) and Modification by Alirocumab: Prespecified Analysis of the ODYSSEY OUTCOMES Randomized Clinical Trial. Circulation. 2020;141:1608–1617.

25. Poller WC, Berger A, Dreger H, Morgera S and Enke-Melzer K. Lipoprotein apheresis in patients with peripheral artery disease and lipoprotein(a)-hyperlipoproteinemia: 2-year follow-up of a prospective single center study. Atheroscler Suppl. 2017;30:174–179.

26. Bhatia HS, Bajaj A, Goonewardena SN and Moriarty PM. Pelacarsen: Mechanism of action and Lp(a)-lowering effect. J Clin Lipidol. 2025;19:1208–1222.

27. Martignoni FV, Cravero E, Tuohy E, Knickelbine T, Sanchez OA and Miedema M. Lipoprotein(a) Testing for Cardiovascular Risk Assessment and Use of Lipid-Lowering Therapy in a Large Midwest Cohort. Am J Prev Cardiol. 2025;23:101267.

28. Wong ND, Fan W, Hu X, Ballantyne C, Hoodgeveen RC, Tsai MY, Browne A and Budoff MJ. Lipoprotein(a) and Long-Term Cardiovascular Risk in a Multi-Ethnic Pooled Prospective Cohort. J Am Coll Cardiol. 2024;83:1511–1525.

29. Trinder M, Paruchuri K, Haidermota S, Bernardo R, Zekavat SM, Gilliland T, Januzzi J, Jr. and Natarajan P. Repeat Measures of Lipoprotein(a) Molar Concentration and Cardiovascular Risk. J Am Coll Cardiol. 2022;79:617–628.

30. Reyes-Soffer G, Ginsberg HN, Berglund L, Duell PB, Heffron SP, Kamstrup PR, Lloyd-Jones DM, Marcovina SM, Yeang C, Koschinsky ML, American Heart Association Council on Arteriosclerosis T, Vascular B, Council on Cardiovascular R, Intervention and Council on Peripheral Vascular D. Lipoprotein(a): A Genetically Determined, Causal, and Prevalent Risk Factor for Atherosclerotic Cardiovascular Disease: A Scientific Statement From the American Heart Association. Arterioscler Thromb Vasc Biol. 2022;42:e48–e60.

